# Clinical efficacy and tolerability of a lignan-rich Norway spruce (*Picea abies*) resin extract cream in adults with atopy-prone skin: a multicenter, randomized, double-blind, vehicle- and benchmark-controlled trial

**DOI:** 10.64898/2026.12.11.26370219

**Authors:** Kamilla Yamileva, Simone Parrotta, Heidi Reijonen, Maryam Ghanbarirad, Evgen Multia

## Abstract

**Background:** Controlled clinical evidence supporting Norway spruce (*Picea abies*) resin extracts for atopy-prone skin remains limited.

**Purpose:** To evaluate the clinical efficacy, tolerability and biological activity of a lignan-rich *P. abies* resin extract cream.

**Study design:** A multicenter, randomized, double-blind, three-arm, vehicle- and benchmark-controlled trial (ClinicalTrials.gov, NCT07573592).

**Methods:** Sixty-six adults with atopy-prone, sensitive skin received a cream containing 20% (w/w) resin extract preparation, its vehicle or Aqualan L twice daily for 21 days. Outcomes included transepidermal water loss (TEWL), hydration, itching, erythema and tape-strip inflammatory biomarkers. Supporting studies included chemical characterization, molecular docking, antimicrobial activity, and skin compatibility assessments.

**Results:** Gas chromatography – mass spectrometry revealed reproducible chemical profiles across three 40 L extract production batches. All 66 participants completed the trial. The extract cream improved TEWL and hydration more than Aqualan L across all four instrumental outcomes (*p* ≤ 0.001), with no significant differences versus vehicle. Day-21 itching and erythema scores were significantly lower than with vehicle at both anatomical sites (*p* = 0.001–0.044). Thymic stromal lymphopoietin (TSLP) decreased by 12.1% versus 2.7% with vehicle (*p* = 0.001), while other inflammatory biomarkers showed no significant between-group differences. Secoisolariciresinol yielded the most favourable TSLP GlideScore (−7.45). No adverse events were reported, and all 200 patch-tested participants showed negative reactions. Laboratory assessments indicated non-cytotoxicity, non-corrosivity, preserved tissue viability, and time-dependent antimicrobial activity against *Staphylococcus aureus*.

**Conclusion:** The lignan-rich *P. abies* resin extract cream demonstrated favorable moisturizing performance and short-term tolerability in adults with atopy-prone, sensitive skin, with potential additional soothing and anti-inflammatory benefits beyond those of the vehicle.

**Highlights:**

- GC–MS revealed consistent profiles across three 40 L production batches of extract.
- The extract cream improved skin barrier function and hydration more than Aqualan L.
- Day-21 itching and erythema scores were lower with the extract cream than vehicle.
- The extract cream reduced tape-strip TSLP by 12.1% versus 2.7% with vehicle.
- All 200 participants with sensitive skin showed negative patch-test reactions.

**Graphical Abstract Text:** A cream containing 20% lignan-rich *Picea abies* resin extract improved skin barrier function and hydration more than Aqualan L in adults with atopy-prone, sensitive skin. Compared with its vehicle, the resin extract cream showed lower itching and erythema scores and a greater reduction in tape-strip TSLP. No adverse events were reported, and all 200 participants in a separate dermatological patch test showed negative reactions.

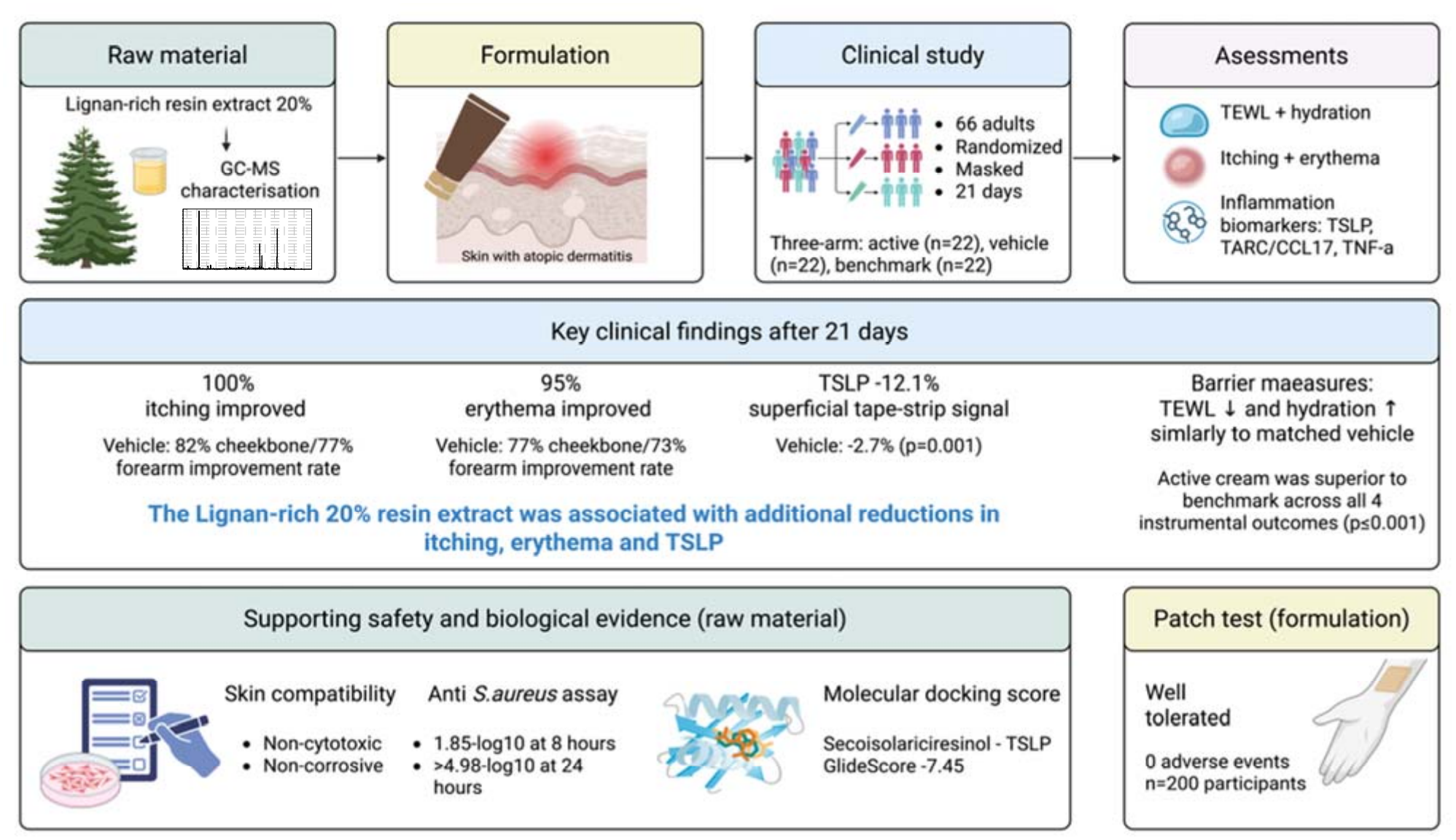

## 1 INTRODUCTION

Atopy-prone skin may exhibit impaired epidermal barrier function, reflected by increased transepidermal water loss (TEWL) (Werner and Lindberg, 1985) and reduced stratum corneum hydration, together with dryness, pruritus and heightened reactivity even in the absence of active eczema. Pruritus is a prominent and often burdensome manifestation of atopic skin disease (Mollanazar et al., 2015) and may be amplified by neuroimmune communication between epidermal keratinocytes and cutaneous sensory nerves. Daily, liberal use of emollients is recommended as baseline care to restore the skin barrier, reduce dryness and help prevent flares (Andrew et al., 2025; Danby et al., 2022). Barrier dysfunction and cutaneous inflammation are closely interconnected. Keratinocyte-derived thymic stromal lymphopoietin (TSLP) promotes type 2 immune responses and itch-associated neuroimmune signaling, whereas TARC/CCL17 provides a complementary marker of local type 2 inflammatory activity (Halling et al., 2023; Koppes et al., 2016; Sano et al., 2013). Both mediators can be quantified non-invasively in stratum corneum tape strips (de Boer et al., 2023; Koppes et al., 2016). Although topical corticosteroids remain first-line treatments for inflammatory flares, concerns about adverse effects (Li et al., 2017) can reduce adherence despite their generally favorable safety when used appropriately (Sidbury et al., 2023). These considerations have increased interest in plant-derived topical formulations suitable for the daily management of sensitive and atopy-prone skin.

Botanical preparations and plant-derived phenolics have been investigated as topicals for atopic dermatitis and atopy-associated skin inflammation. A randomized, double-blind, vehicle-controlled half-side trial showed that a *Hypericum perforatum* cream improved atopic dermatitis signs compared with vehicle, supporting the feasibility of controlled clinical testing of topical botanical preparations (Schempp et al., 2003). More recent studies have shown that plant-derived compounds and herbal formulations can attenuate experimental atopic dermatitis through effects on barrier function, inflammatory mediators, pruritus pathways, and epithelial cytokines (Chen et al., 2025; Hou et al., 2022; Kim et al., 2023). Norway spruce (*Picea abies*) resin preparations have demonstrated antimicrobial (Haapakorva et al., 2018; Rautio et al., 2007; Sipponen and Laitinen, 2011; Yamileva et al., 2026, 2025), wound-healing (Jokinen and Sipponen, 2016; Sipponen et al., 2008), and anti-inflammatory activities (Haapakorva et al., 2023; Parrotta et al., 2026; Yamileva et al., 2025). In particular, spruce-derived lignans and other phenolic constituents exhibit biological activities relevant to the modulation of cutaneous inflammation and skin repair. Human repeat-insult patch testing has also indicated low irritation and sensitisation potential for a medical-grade Norway spruce resin salve (Yamileva and Multia, 2025). Despite these promising findings, controlled clinical evidence supporting the use of *P. abies* resin extracts in atopy-prone skin remains limited. The present study therefore evaluated the clinical efficacy, soothing effects and tolerability of a cream containing a lignan-rich *P. abies* resin extract in adults with atopy-prone, sensitive skin.

In this study, a lignan-rich resin extract was developed using a purification process that removed volatile odor-forming constituents and minimized the content of oxidized resin acids associated with sensitization risk, yielding an essentially odorless preparation intended for repeated topical application. Its clinical efficacy and tolerability were evaluated in a multicenter, randomized, double-blind, three-arm, vehicle- and benchmark-controlled clinical trial. The *P. abies* cream containing 20% (w/w) of the lignan-rich extract preparation was compared with its composition-matched vehicle and a benchmark emollient during 21 days of twice-daily use. Prespecified outcomes included TEWL, corneometric hydration, participant-reported itching, dermatologist-assessed erythema, forearm tape-strip concentrations of TSLP, TARC/CCL17 and TNF-α, participant-reported acceptability and safety. Complementary studies assessed cytotoxicity, skin corrosion, reconstructed-skin compatibility, and time-dependent activity against *Staphylococcus aureus*. Exploratory molecular docking was used to examine predicted interactions between chemically identified extract constituents and TSLP.

## 2 MATERIALS AND METHODS

### 2.1 Trial design, setting and oversight

This 21-day, multicenter, parallel-group, randomized, double-blind, vehicle- and benchmark-controlled clinical efficacy study was coordinated by Complife Italia S.r.l. (San Martino Siccomario, Italy). The study design included six clinical research facilities located in San Martino Siccomario, Milan, Garbagnate Milanese, Biella and Rende (Italy), and Bucharest (Romania). Sixty-six adults were allocated in a 1:1:1 ratio to the *P. abies* resin extract cream, its corresponding vehicle or a benchmark emollient (Figure 1).

**Figure 1.**
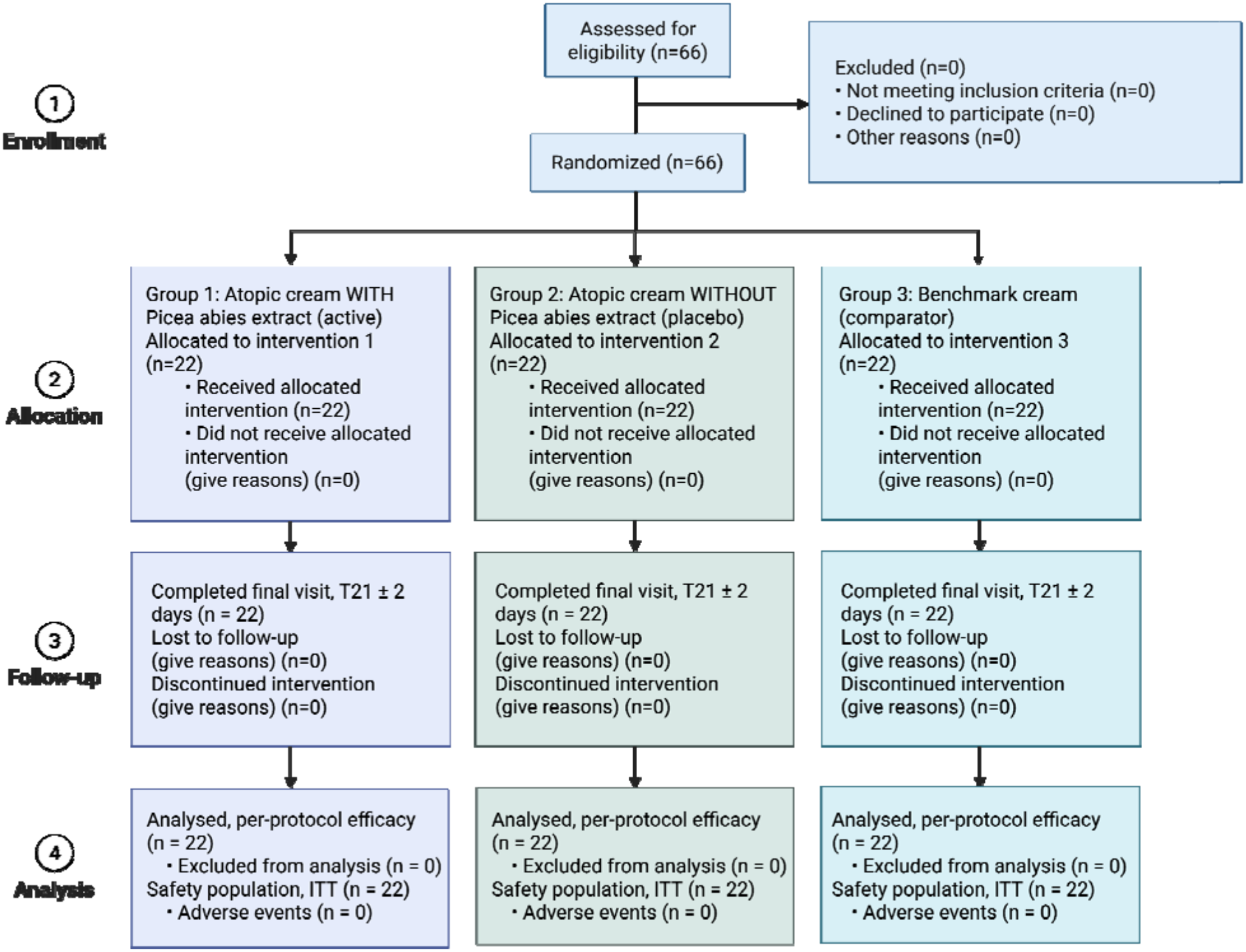
CONSORT flow diagram of participant enrolment, randomization, allocation, follow-up and analysis. All 66 randomized participants received their allocated intervention, completed the 21-day study and were included in the per-protocol efficacy and safety analyses. No participants discontinued treatment or were lost to follow-up.

Assessments were performed at baseline (T0) and after 21 days of treatment (T21 ± 2 days). Treatment tolerability was assessed throughout the study by monitoring adverse events and their potential relationship to the assigned treatment. The International Ethics and Integrity Committee, Lainate, Italy (IRB00015082), approved the study protocol (IT0000844/25 rev02) on 14 November 2025. All participants provided written informed consent and privacy authorization before undergoing study-specific procedures. The study was conducted in accordance with the ethical principles of the Declaration of Helsinki and guided by the principles of Good Clinical Practice (GCP). The study was originally conducted within a cosmetic efficacy evaluation framework and was retrospectively registered at ClinicalTrials.gov (NCT07573592).

### 2.2 Participants

Adults aged 18–60 years were eligible if they had atopy-prone, sensitive and reactive skin on the cheekbones and forearms, characterized by redness, itching and other skin discomforts, with screening TEWL ≥20 g m⁻² h⁻¹ on the cheekbones and ≥10 g m⁻² h⁻¹ on the forearms. Enrolment was restricted to participants of Caucasian ethnicity. Exclusion criteria included diseases or treatments likely to interfere with study outcomes, known hypersensitivity to product ingredients, a history of hypersensitivity to cosmetic products or other relevant materials, concurrent participation in another clinical trial, participation in a similar study within the preceding 14 days, pregnancy, breastfeeding and inability to comply with the study protocol. Eligible participants were required to have stable pharmacological therapy, where applicable, for at least one month before enrolment and to maintain their usual daily routines and lifestyle throughout the study.

### 2.3 Randomization and masking

A restricted randomization sequence was generated using a Wei urn-type algorithm. An independent technician dispensed the study products according to the allocation sequence and was not involved in outcome assessments. All study products were supplied in identical, anonymous packaging. Participants, investigators and outcome assessors remained masked to treatment allocation throughout the study.

### 2.4 Preparation and chemical characterization of the *Picea abies* resin extract

Norway spruce (*Picea abies* (L.) H. Karst., family Pinaceae) resin was manually harvested from the bark of spruce trees in Finland. The resin was extracted and purified by Repolar Pharmaceuticals using a proprietary process designed to reduce volatile odor-forming constituents and oxidized resin-acid fractions. The resulting aqueous extract was spray-dried, and the recovered powder was used to prepare the lignan-rich resin extract (Lignan G) used for the cream (see more details in Supplementary Information).

Three production batches of aqueous resin extract, 40 L each, were characterized by GC–MS (Shimadzu GCMS-QP2020SE, Japan) using a modified version of previously published methods (Yamileva et al., 2025; Parrotta et al., 2026). Briefly, following ethanol extraction and trimethylsilyl (Sigma-Aldrich) derivatization, compounds were identified with GC-MS by comparison of EI-MS spectra with literature data and the NIST 2017 mass spectral library. Compositions were calculated using heptadecanoic acid and betulin as internal standards. Each batch was analyzed in triplicate. Detailed analytical procedures are provided in Supplementary Information.

### 2.5 Formulations, administration and adherence

The active cream contained 20% (w/w) of the lignan-rich *Picea abies* resin extract preparation (Lignan G) incorporated into an emollient base. The vehicle consisted of the same emollient base without the extract, while Aqualan L (Orion Pharma, Finland) served as the benchmark emollient. The ingredient compositions of all three formulations are provided in Supplementary Table S1. Participants were instructed to apply a thin layer twice daily to clean, dry facial and body skin for 21 days. Treatment adherence was assessed by weighing the product containers before dispensing and upon return.

### 2.6 Clinical outcomes and assessments

#### 2.6.1 Instrumental assessments

TEWL and stratum corneum hydration were measured on the cheekbones and forearms at baseline (T0) and after 21 days of product use (T21). TEWL was measured using a Tewameter® TM 300/TM HEX based on water vapor diffusion and expressed in g m⁻² h⁻¹. Stratum corneum hydration was assessed using a Corneometer® based on skin electrical capacitance and expressed in arbitrary units (Courage+Khazaka electronic GmbH, Cologne, Germany). All measurements were performed under controlled environmental conditions (18–26°C and 40–60% relative humidity) following 15–20 min of acclimatization.

#### 2.6.2 Clinical signs

At baseline (T0) and after 21 days of product use (T21), physical signs (oedema, desquamation, and skin dryness) and participant-reported functional signs (stinging, burning, and skin tightness) were assessed on the cheekbones and forearms. Itching and redness were additionally evaluated at both anatomical sites. Each clinical parameter was assessed using a five-point ordinal scale (0 = absent, 1 = very mild, 2 = mild, 3 = moderate and 4 = severe). Clinical improvement was expressed as the proportion of participants exhibiting a reduction in severity score from baseline to day 21.

#### 2.6.3 Tape-strip biomarkers

Stratum corneum samples were collected from the forearm at baseline (T0) and after 21 days of product use (T21) using Corneofix® adhesive strips (Courage+Khazaka electronic GmbH, Cologne, Germany). The first strip was discarded, and ten consecutive strips were collected from two adjacent skin areas using a pressure-controlled applicator. Samples were stored at −80°C until analysis. Thymic stromal lymphopoietin (TSLP), thymus- and activation-regulated chemokine (TARC/CCL17) and tumor necrosis factor alpha (TNF-α) were extracted from the collected tape strips and quantified using enzyme-linked immunosorbent assays (ELISA). Cytokine concentrations were expressed in pg/mL of the extraction solution.

#### 2.6.4 Questionnaire and safety

At T21, participants completed a self-assessment questionnaire covering perceived efficacy, sensory properties, overall satisfaction and future-use intentions. Responses were analyzed descriptively and expressed as percentages of participants providing positive responses (completely agree/agree, very satisfied/satisfied or yes, as applicable). Treatment tolerability was monitored throughout the study by the principal investigator. New or worsened physical and functional signs were recorded, including their intensity, location, onset, duration, frequency, outcome and relationship to the assigned product. Adverse events were assessed for their relationship to treatment, and all serious adverse events and treatment-related reactions were monitored until resolution or stabilization.

### 2.7 Supporting in vitro, patch test, and in silico studies

#### 2.7.1 Cytotoxicity of *Picea abies* resin extract

The cytotoxicity of *P. abies* resin extract at 20% and 100% concentrations was evaluated using the agar diffusion method according to ISO 10993-5:2009. Murine L929 fibroblasts (ATCC, Manassas, VA, USA) were cultured in minimum essential medium (MEM) and covered with a 1% agar-containing medium. Samples (20 µL) were applied to the solidified agar layer and incubated for 24 ± 2 h at 37 ± 1°C. Cytotoxic reactivity was graded on a scale from 0 (none) to 4 (severe), with grades above 2 classified as cytotoxic. Complete culture medium and 1% sodium dodecyl sulphate (SDS) served as negative and positive controls, respectively.

#### 2.7.2 Skin corrosion of *Picea abies* resin extract

Skin corrosion was assessed according to OECD Test Guideline 431 using a reconstructed human epidermis model (EpiDerm™, MatTek In Vitro Life Science Laboratories). Tissues were exposed to 100 µL of *P. abies* resin extract at 20% for 3 min or 1 h, followed by assessment of tissue viability using the MTT assay. Sterile water and 8 N potassium hydroxide (KOH) served as negative and positive controls, respectively. The test material was classified as non-corrosive if relative tissue viability was ≥50% after 3 min and ≥15% after 1 h of exposure. Tissue viability was expressed relative to the corresponding negative controls.

#### 2.7.3 Reconstructed-skin compatibility of *Picea abies* resin extract

Tissue compatibility was assessed using reconstructed human full-thickness skin (EpiDerm Full Thickness™, MatTek In Vitro Life Science Laboratories) under non-stimulated and pro-inflammatory cytokine-stimulated conditions, the latter intended to mimic atopic dermatitis. Tissues were treated for 24 h with *P. abies* resin extract at 20%, its corresponding solvent, Dulbecco’s phosphate-buffered saline (DPBS) or hydrocortisone ointment (10 mg/g; Maxicortan). Tissue viability was determined using the MTT assay and expressed relative to the corresponding DPBS control under each experimental condition. Viability results were evaluated descriptively.

#### 2.7.4 Human dermatological patch testing of the *P. abies* resin extract cream

The *P. abies* resin extract cream was evaluated using a dermatologist-supervised, single-application patch test according to the Jadassohn–Bloch method modified by Rudzki (dr Nowaczyk Centrum Badań i Innowacji, Wrocław, Poland). The study included 200 healthy adults aged 18–65 years with sensitive skin and a history of allergy. Participants were of Caucasian ethnicity, with Fitzpatrick skin phototypes I–IV and clinically normal skin at the application site. The dermatological patch test was conducted in accordance with the principles of the Declaration of Helsinki, Regulation (EC) No 1223/2009 on cosmetic products and Cosmetics Europe guidelines for the assessment of human skin compatibility. All participants provided voluntary consent before participation. The cream was applied to filter paper in Finn Chamber patches placed on the arm or interscapular region. Patches were removed after 48 h, and dermatological assessments were performed 15-20 min after removal and subsequently at 72 h. Skin reactions were graded using the International Contact Dermatitis Research Group (ICDRG) scale: negative (−), doubtful (?), mild positive (+), strong positive (++), very strong positive (+++) or irritant reaction (IR).

#### 2.7.5 Molecular docking

Molecular docking was performed to explore potential interactions between resin-derived compounds and TSLP, following the previously described methodology (Parrotta et al., 2026). Structural models of TSLP isoforms 1 and 2 were generated using AlphaFold2 implemented in ColabFold (version 1.5.5) and prepared using the Protein Preparation Wizard in Maestro (Schrödinger, version 14.0.132). Protein protonation states were assigned at pH 7.4 using Epik and PROPKA, followed by energy minimisation with the OPLS4 force field and a heavy-atom RMSD restraint of 0.30 Å. Potential ligand-binding sites on each prepared model were identified using SiteMap (Schrödinger), and receptor grids were generated at the predicted sites. Ligand structures retrieved from PubChem were prepared using LigPrep with the OPLS4 force field at pH 7.0, accounting for relevant ionisation states and tautomers while retaining the original stereochemistry. Molecular docking was done using Glide in standard-precision (SP) mode with flexible ligand sampling and post-docking minimization. Predicted interactions were evaluated using GlideScore and visual inspection of docking poses, with more negative scores indicating more favourable predicted interactions within the evaluated docking systems. Topical corticosteroids were included as reference compounds because of their established use in the management of atopic dermatitis.

#### 2.7.6 Time-kill assessment of *Picea abies* resin extract against *Staphylococcus aureus*

The antimicrobial activity of *P. abies* resin extract at 20% against *S. aureus* ATCC 6538 was evaluated using a time-kill procedure based on ASTM E2315. The test material (5 mL) was inoculated with 50 µL of bacterial suspension and incubated at 20 ± 2°C. Aliquots were collected at 1, 5, 10, 30 and 60 min and at 4, 8 and 24 h, followed by neutralization for at least 15 min in LPT dilution broth containing 3% polysorbate 80. Surviving bacteria were enumerated by serial dilution and pour plating on tryptic soy agar, followed by incubation at 35°C for 2–5 days. Saline served as the control. Log₁₀ reductions were calculated relative to the time-matched controls. All measurements were performed in duplicate.

### 2.8 Statistical analysis

The target sample size was 60 completers (20 per group), with 66 participants enrolled to account for an anticipated attrition rate of approximately 10%. Efficacy analyses were based on the per-protocol population, while safety analyses included all participants who received the assigned product. All participants completed the study, and no missing-data imputation was required. Continuous outcomes are presented as mean ± standard error (SE) and mean individual percentage changes from baseline. Within-group comparisons between baseline and day 21 were performed using paired Student’s *t*-tests, while between-group differences in individual percentage changes were assessed using one-way analysis of variance (ANOVA) followed by Tukey’s post hoc test. Ordinal clinical scores were analyzed using Wilcoxon signed-rank tests for within-group comparisons between baseline and day 21 and Mann–Whitney U tests for unadjusted between-group comparisons of day-21 scores. Clinical improvement rates, questionnaire responses and adverse events were summarized descriptively as frequencies and percentages. Statistical analyses of clinical data were done using NCSS 10 (NCSS LLC, Kaysville, UT, USA), with statistical significance set at *p* < 0.05. Time-kill reductions and molecular docking scores were evaluated descriptively.

## 3 RESULTS

### 3.1 Chemical characterization of *Picea abies* resin extract by GC-MS

The purification process yielded an essentially odorless resin extract. Despite the inherent compositional variability of naturally harvested spruce resin, GC-MS chromatograms of three independently manufactured 40 L production batches demonstrated consistent chromatographic fingerprints, with comparable relative abundances of the principal lignans and phenolic acids (Supplementary Figure S1). Lignans and phenolic acids accounted for 61.47 ± 1.16% and 37.46 ± 1.29% of the selected total ion chromatogram (TIC) peak areas (Table 1). Pinoresinol and p-coumaric acid were the predominant identified compounds, followed by two isolariciresinol-type compounds and secoisolariciresinol. Representative annotated chromatogram and experimental EI mass spectra with proposed molecular structures are presented in Supplementary Figures S2 and S3. Mass-normalized semi-quantitative contents are provided in Supplementary Table S2.

**Table 1.**
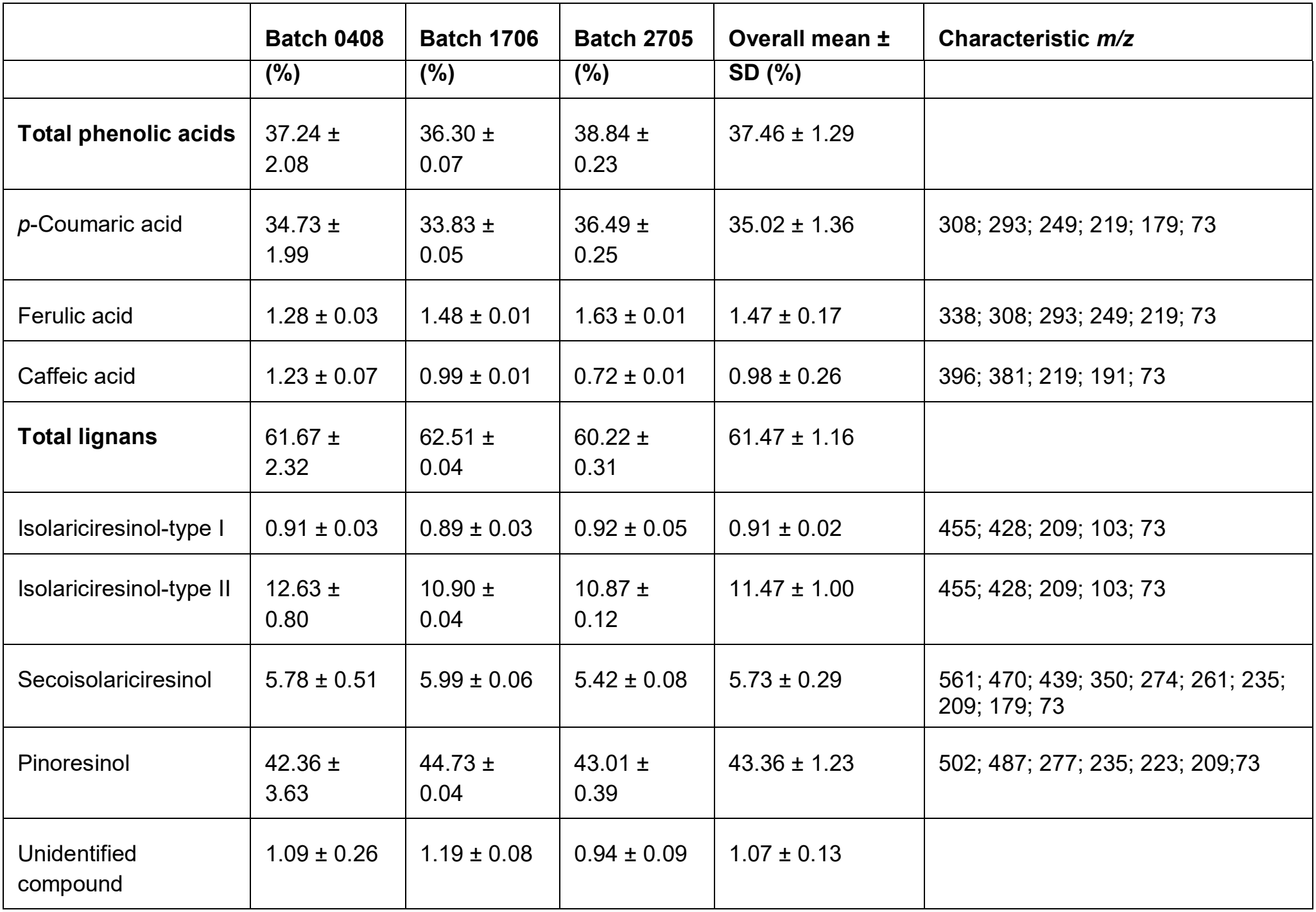
GC–MS characterization of three independently manufactured 40 L batches of lignan-rich *Picea abies* resin extract. Relative abundances are expressed as percentages of the summed selected total ion chromatogram (TIC) peak areas. Batch-specific values represent mean ± SD of triplicate analyses, while overall values represent mean ± SD across the three production batches.

|  | **Batch 0408 (%)** | **Batch 1706 (%)** | **Batch 2705 (%)** | **Overall mean ± SD (%)** | **Characteristic *m/z*** |
|---|---|---|---|---|---|
| **Total phenolic acids** | 37.24 ± 2.08 | 36.30 ± 0.07 | 38.84 ± 0.23 | 37.46 ± 1.29 |  |
| *p*-Coumaric acid | 34.73 ± 1.99 | 33.83 ± 0.05 | 36.49 ± 0.25 | 35.02 ± 1.36 | 308; 293; 249; 219; 179; 73 |
| Ferulic acid | 1.28 ± 0.03 | 1.48 ± 0.01 | 1.63 ± 0.01 | 1.47 ± 0.17 | 338; 308; 293; 249; 219; 73 |
| Caffeic acid | 1.23 ± 0.07 | 0.99 ± 0.01 | 0.72 ± 0.01 | 0.98 ± 0.26 | 396; 381; 219; 191; 73 |
| **Total lignans** | 61.67 ± 2.32 | 62.51 ± 0.04 | 60.22 ± 0.31 | 61.47 ± 1.16 |  |
| Isolariciresinol-type I | 0.91 ± 0.03 | 0.89 ± 0.03 | 0.92 ± 0.05 | 0.91 ± 0.02 | 455; 428; 209; 103; 73 |
| Isolariciresinol-type II | 12.63 ± 0.80 | 10.90 ± 0.04 | 10.87 ± 0.12 | 11.47 ± 1.00 | 455; 428; 209; 103; 73 |
| Secoisolariciresinol | 5.78 ± 0.51 | 5.99 ± 0.06 | 5.42 ± 0.08 | 5.73 ± 0.29 | 561; 470; 439; 350; 274; 261; 235; 209; 179; 73 |
| Pinoresinol | 42.36 ± 3.63 | 44.73 ± 0.04 | 43.01 ± 0.39 | 43.36 ± 1.23 | 502; 487; 277; 235; 223; 209;73 |
| Unidentified compound | 1.09 ± 0.26 | 1.19 ± 0.08 | 0.94 ± 0.09 | 1.07 ± 0.13 |  |

### 3.2 Participant flow and baseline characteristics

Sixty-six participants were randomized in a 1:1:1 ratio to the *P. abies* cream, its corresponding vehicle or a benchmark emollient (22 per group). All participants received the assigned product, completed the 21-day study and were included in the efficacy and safety analyses (Figure 1). No protocol deviations were recorded. The mean age of the study population was 38.5 years (range: 18–60 years), and 53 participants (80.3%) were women and 13 (19.7%) were men. The mean ages of participants in the *P. abies* resin extract cream, vehicle and benchmark groups were 42.1, 35.1 and 38.3 years, respectively. Baseline cheekbone TEWL values were similar across the three groups (22.9, 23.3 and 22.4 g m⁻² h⁻¹, respectively), whereas mean forearm TEWL was slightly higher in the *P. abies* group (16.0 g m⁻² h⁻¹) than in the vehicle and benchmark groups (both 14.5 g m⁻² h⁻¹). Detailed baseline demographic and instrumental characteristics are presented in Table 2. All participants were considered compliant with the treatment regimen, with mean product consumption of 54.8, 56.2 and 56.6 g in the *P. abies*, vehicle and benchmark groups, respectively.

**Table 2.** Baseline demographic characteristics and TEWL by randomized treatment group. Continuous variables are presented as mean ± standard error (range).

| **Characteristic** | ***Picea abies* resin extract cream (n=22)** | **Vehicle cream (n=22)** | **Benchmark cream (n=22)** |
|---|---|---|---|
| Age, years | 42.1 ± 2.5 (22–60) | 35.1 ± 3.0 (18–59) | 38.3 ± 2.9 (20–60) |
| Female sex, n (%) | 19 (86.4) | 18 (81.8) | 16 (72.7) |
| Male sex, n (%) | 3 (13.6) | 4 (18.2) | 6 (27.3) |
| Cheekbone TEWL, g m<sup>-2</sup> h<sup>-1</sup> | 22.9 ± 0.5 (20.1–27.5) | 23.3 ± 0.6 (20.2–31.0) | 22.4 ± 0.3 (20.3–25.1) |
| Forearm TEWL, g m<sup>-2</sup> h<sup>-1</sup> | 16.0 ± 0.7 (11.5–21.6) | 14.5 ± 0.5 (10.7–19.6) | 14.5 ± 0.6 (10.5–20.1) |

### 3.3 Barrier function and hydration

After 21 days, the *P. abies* cream reduced mean cheekbone TEWL from 22.9 to 19.0 g m⁻² h⁻¹ (−16.6%) and forearm TEWL from 16.0 to 13.8 g m⁻² h⁻¹ (−15.0%). Stratum corneum hydration increased from 30.4 to 37.9 arbitrary units on the cheekbones (+26.3%) and from 30.7 to 37.5 arbitrary units on the forearms (+21.8%; all within-group p < 0.001). No statistically significant differences were observed between the *P. abies* cream and its vehicle in percentage changes in cheekbone TEWL (p = 0.230), forearm TEWL (p = 0.579), cheekbone hydration (p = 0.402) or forearm hydration (p = 0.464). In contrast, improvements with the *P. abies* cream were significantly greater than those with the benchmark emollient (Table 3) for cheekbone and forearm TEWL (both p < 0.001), cheekbone hydration (p < 0.001) and forearm hydration (p = 0.001).

**Table 3.** Changes in TEWL and stratum corneum hydration following 21 days of treatment with the *P. abies* resin extract cream, vehicle cream and benchmark emollient. Values are presented as mean ± SE at baseline and day 21, with mean individual percentage changes from baseline in parentheses (n = 22 per group). Between-group comparisons were based on individual percentage changes from baseline using one-way ANOVA followed by Tukey’s post hoc test. Statistically significant *p*-values (*p* < 0.05) are indicated in bold.

| **Outcome** | **Active** | **Vehicle** | **Benchmark** | ***p*, active vs vehicle** | ***p*, active vs benchmark** | ***p,* vehicle vs benchmark** |
|---|---|---|---|---|---|---|
| Cheekbone TEWL, g m<sup>-2</sup> h<sup>-1</sup> | 22.9 ± 0.5 to 19.0 ± 0.5 (-16.6%) | 23.3 ± 0.6 to 20.4 ± 0.7 (-12.5%) | 22.4 ± 0.3 to 20.9 ± 0.4 (-6.7%) | 0.230 | **<0.001** | 0.056 |
| Forearm TEWL, g m<sup>-2</sup> h<sup>-1</sup> | 16.0 ± 0.7 to 13.8 ± 0.8 (-15.0%) | 14.5 ± 0.5 to 12.6 ± 0.5 (-12.5%) | 14.5 ± 0.6 to 14.0 ± 0.6 (-3.2%) | 0.579 | **<0.001** | **0.001** |
| Cheekbone hydration, corneometric units | 30.4 ± 1.3 to 37.9 ± 1.5 (+26.3%) | 32.7 ± 1.3 to 39.3 ± 1.4 (+21.1%) | 33.5 ± 1.5 to 36.4 ± 1.8 (+8.6%) | 0.402 | **<0.001** | **0.007** |
| Forearm hydration, corneometric units | 30.7 ± 1.2 to 37.5 ± 1.9 (+21.8%) | 28.6 ± 1.5 to 33.4 ± 1.4 (+17.8%) | 32.5 ± 1.3 to 35.4 ± 1.4 (+9.2%) | 0.464 | **0.001** | **0.030** |

### 3.4 Itching, erythema and other clinical signs

After 21 days, itching improved in all 22 participants receiving the *P. abies* cream at both anatomical sites (Figure 2). Corresponding improvements with the vehicle were observed in 18/22 participants (81.8%) on the cheekbones and 17/22 (77.3%) on the forearms, and with the benchmark emollient in 9/22 (40.9%) and 8/22 (36.4%), respectively. At day 21, itching scores were significantly lower in the *P. abies* group than in the vehicle group on the cheekbones (p = 0.029) and forearms (p = 0.031), and in the benchmark group at both sites (both p < 0.001).

**Figure 2.**
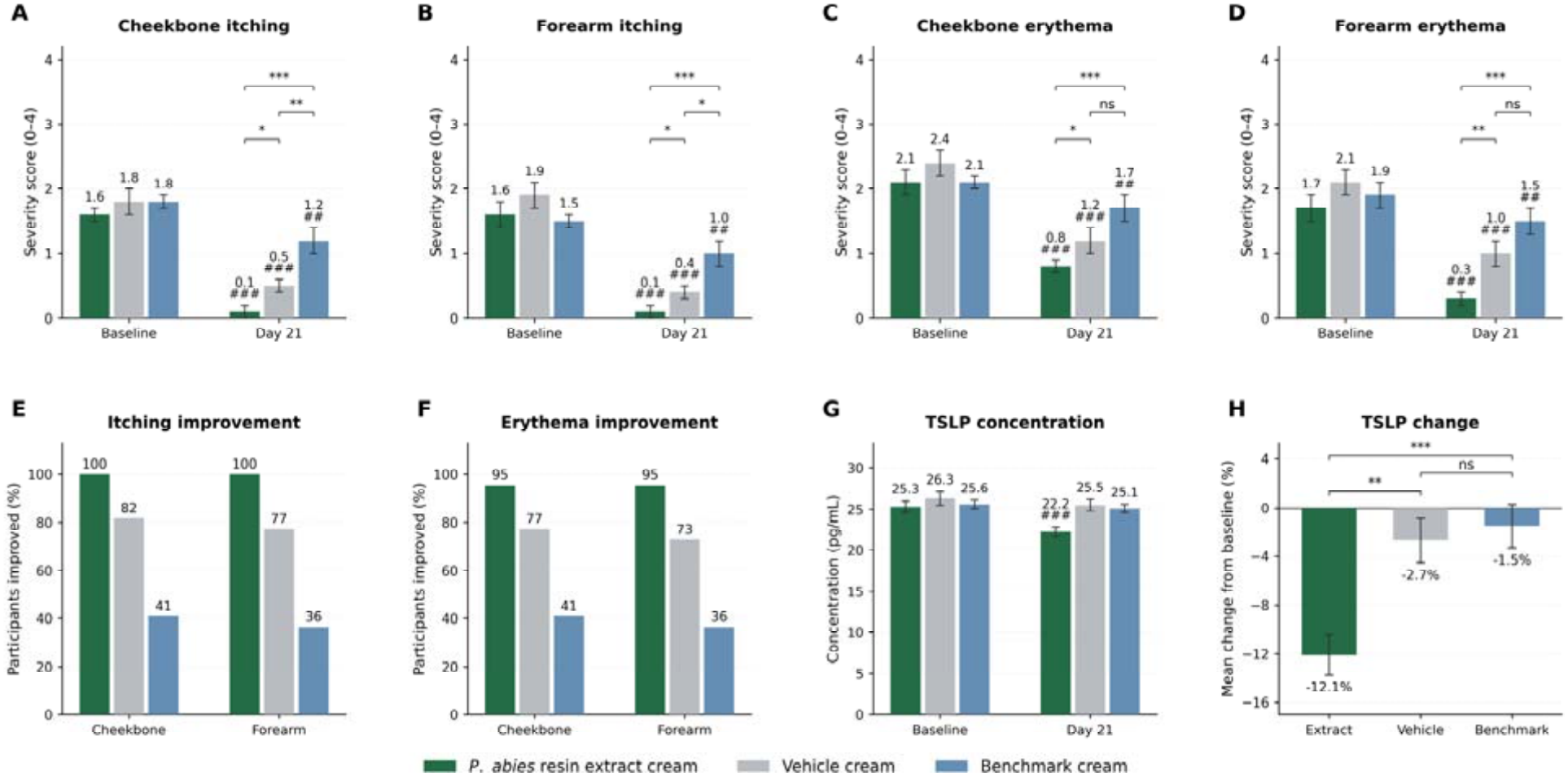
Clinical outcomes following 21 days of treatment with the *P. abies* resin extract cream, vehicle cream and benchmark cream. (A–D) Cheekbone and forearm itching and erythema severity scores at baseline and day 21. (E, F) Proportions of participants showing improvement in itching and erythema, respectively. (G) Tape-strip thymic stromal lymphopoietin (TSLP) concentrations at baseline and day 21. (H) Mean individual percentage changes in TSLP concentrations from baseline. Quantitative data are presented as mean ± SE (n = 22 per group). Within-group comparisons were performed using Wilcoxon signed-rank tests (A–D) or paired Student’s t-tests (G). Between-group comparisons were performed using Mann–Whitney tests on day-21 ordinal scores (A–D) or one-way ANOVA followed by Tukey’s post hoc test of individual percentage changes from baseline (H). Statistical significance is indicated by # p < 0.05, ## p < 0.01 and ### p < 0.001 for within-group comparisons, and * p < 0.05, ** p < 0.01 and *** p < 0.001 for between-group comparisons; ns, not significant.

Erythema improved in 21/22 participants (95.5%) receiving the *P. abies* cream at each anatomical site, compared with 17/22 (77.3%) and 16/22 (72.7%) with the vehicle and 9/22 (40.9%) and 8/22 (36.4%) with the benchmark emollient on the cheekbones and forearms, respectively. At day 21, erythema scores were significantly lower in the *P. abies* group than in the vehicle group on the cheekbones (p = 0.044) and forearms (p = 0.001), and in the benchmark group at both sites (both p < 0.001; Table 4). Skin dryness and tightness also improved during the intervention, whereas desquamation, burning and stinging were less prevalent at baseline, limiting their statistical evaluation.

**Table 4.**
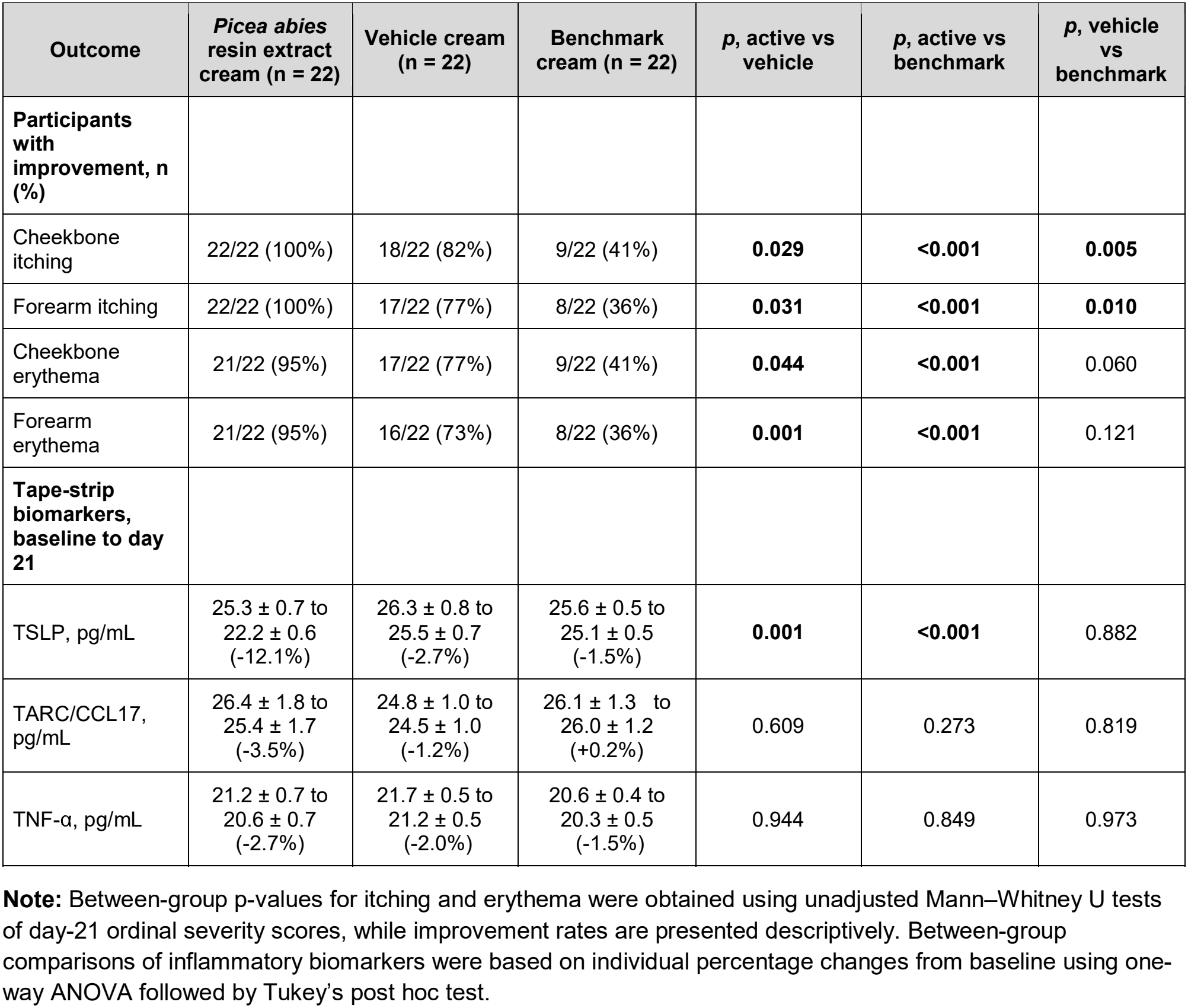
Clinical improvement in itching and erythema and changes in tape-strip inflammatory biomarker concentrations following 21 days of treatment with the *P. abies* resin extract cream, vehicle cream, and benchmark emollient. Statistically significant *p*-values (*p* < 0.05) are indicated in bold. TSLP = thymic stromal lymphopoietin; TARC/CCL17 = thymus- and activation-regulated chemokine; TNF-α = tumor necrosis factor alpha.

| **Outcome** | ***Picea abies* resin extract cream (n = 22)** | **Vehicle cream (n = 22)** | **Benchmark cream (n = 22)** | ***p*, active vs vehicle** | ***p*, active vs benchmark** | ***p*, vehicle vs benchmark** |
|---|---|---|---|---|---|---|
| **Participants with improvement, n (%)** |  |  |  |  |  |  |
| Cheekbone itching | 22/22 (100%) | 18/22 (82%) | 9/22 (41%) | **0.029** | **<0.001** | **0.005** |
| Forearm itching | 22/22 (100%) | 17/22 (77%) | 8/22 (36%) | **0.031** | **<0.001** | **0.010** |
| Cheekbone erythema | 21/22 (95%) | 17/22 (77%) | 9/22 (41%) | **0.044** | **<0.001** | 0.060 |
| Forearm erythema | 21/22 (95%) | 16/22 (73%) | 8/22 (36%) | **0.001** | **<0.001** | 0.121 |
| **Tape-strip biomarkers, baseline to day 21** |  |  |  |  |  |  |
| TSLP, pg/mL | 25.3 ± 0.7 to 22.2 ± 0.6 (-12.1%) | 26.3 ± 0.8 to 25.5 ± 0.7 (-2.7%) | 25.6 ± 0.5 to 25.1 ± 0.5 (-1.5%) | **0.001** | **<0.001** | 0.882 |
| TARC/CCL17, pg/mL | 26.4 ± 1.8 to 25.4 ± 1.7 (-3.5%) | 24.8 ± 1.0 to 24.5 ± 1.0 (-1.2%) | 26.1 ± 1.3 to 26.0 ± 1.2 (+0.2%) | 0.609 | 0.273 | 0.819 |
| TNF-α, pg/mL | 21.2 ± 0.7 to 20.6 ± 0.7 (-2.7%) | 21.7 ± 0.5 to 21.2 ± 0.5 (-2.0%) | 20.6 ± 0.4 to 20.3 ± 0.5 (-1.5%) | 0.944 | 0.849 | 0.973 |

**Note:** Between-group p-values for itching and erythema were obtained using unadjusted Mann–Whitney U tests of day-21 ordinal severity scores, while improvement rates are presented descriptively. Between-group comparisons of inflammatory biomarkers were based on individual percentage changes from baseline using one-way ANOVA followed by Tukey’s post hoc test.

### 3.5 Participant-reported efficacy and acceptability

All 22 participants using the *P. abies* cream reported that their skin felt hydrated and nourished and that the product provided comfort. Positive responses were 95.5% for soothed skin, reduced discomfort, softer skin, skin preservation and formation of a protective film, 90.9% for improved overall appearance, increased suppleness, protection from external factors and suitability for the participant’s skin type, and 81.8% for reduced sensitivity and redness. Sensory ratings were less uniformly positive: 54.5% considered the odor pleasant, 68.2% reported rapid absorption, 77.3% rated the texture as pleasant and the product easy to apply, and 86.4% reported that it did not leave the skin sticky. Overall, 86.4% were satisfied or very satisfied and 77.3% would consider using the product again, compared with 77.3% and 63.6% for the vehicle and 50.0% and 45.5% for the benchmark, respectively.

### 3.6 Tape-strip biomarkers

After 21 days, mean TSLP concentrations decreased from 25.3 to 22.2 pg/mL in the *P. abies* cream group, corresponding to a mean reduction of 12.1% (p < 0.001). TSLP concentrations decreased in all 22 participants receiving the *P. abies* cream (Figure 2). Smaller, non-significant reductions were observed with the vehicle, from 26.3 to 25.5 pg/mL (−2.7%; p = 0.096), and the benchmark emollient, from 25.6 to 25.1 pg/mL (−1.5%; p = 0.274). The reduction with the *P. abies* cream was significantly greater than that with both the vehicle (p = 0.001) and the benchmark emollient (p < 0.001). Neither TARC/CCL17 nor TNF-α concentrations changed significantly in any treatment group. No significant differences in percentage changes were observed between the *P. abies* cream and the vehicle or benchmark emollient for TARC/CCL17 (p = 0.609 and 0.273, respectively) or TNF-α (p = 0.944 and 0.849, respectively; Table 4).

### 3.7 In silico docking

Molecular docking was performed to explore potential interactions between detected compounds of *P. abies* resin extract and TSLP. Across the evaluated structural models and predicted binding sites of TSLP isoforms 1 and 2, secoisolariciresinol yielded the most favorable GlideScore (−7.45), followed by p-coumaric acid (−5.87), isolariciresinol (−5.80), pinoresinol (−5.35) and ferulic acid (−5.29). The most favorable predicted interactions for TSLP isoforms 1 and 2 were obtained with secoisolariciresinol and p-coumaric acid (Table 5), respectively. The complete docking results for both TSLP isoforms are presented in Supplementary Figure S4.

**Table 5.** Safety and skin tolerability, antimicrobial activity, and molecular docking findings for the *P. abies* resin extract and the cream.

| **Assessment** | **Test system** | **Results** | **Outcome** |
|---|---|---|---|
| Human patch test | *P. abies* cream: 200 adults with sensitive skin, Finn Chamber application for 48 h, readings after removal and at 72 h. | Negative reactions in 200/200 participants | No reactions observed. |
| *In vitro* Cytotoxicity | ISO 10993-5 agar diffusion, L929 fibroblasts, 24 h. | Reactivity grade 1 (20% extract) and grade 2 (undiluted extract) | Slight and mild reactivity, respectively. Both are below cytotoxicity threshold. |
| *In vitro* Skin corrosion | OECD 431 reconstructed human epidermis, 3 min and 1 h following exposure to the 20% extract. | Tissue viability of 110.3% and 97.7%, respectively. | Non-corrosive. |
| *In vitro* Reconstructed-skin compatibility | Non-stimulated and cytokine-stimulated EpiDerm Full Thickness tissues, 24 h. | Tissue viability of 123% and 105%, respectively, relative to corresponding controls. | No observed reduction in relative MTT viability. |
| *In vitro* Antimicrobial activity | ASTM E2315-based time-kill assay against *S. aureus* ATCC 6538 | At 20%, *P. abies* resin extract reduced viable counts by 1.85 log<sub>10</sub> after 8 h and by >4.98 log<sub>10</sub> after 24 h. | Time-dependent anti-*S. aureus* activity. |
| *In silico* molecular docking | Glide SP docking of identified resin extract constituents against structural models of TSLP isoforms 1 and 2 | Secoisolariciresinol showed the most favourable TSLP GlideScore (−7.45), followed by p-coumaric acid (−5.87), and isolariciresinol (−5.80). | Predicted molecular interactions with TSLP |

### 3.8 Safety and reconstructed-skin compatibility

No adverse events were reported among the 66 participants during the 21-day clinical study. In the ISO 10993-5 agar-diffusion assay (Supplementary Figure S5, Table 5), the 20% *P. abies* resin extract and undiluted *P. abies* resin extract preparations produced reactivity grades of 1 and 2, respectively. Neither preparation exceeded the cytotoxicity threshold (grade > 2) and both were classified as non-cytotoxic under the experimental conditions.

In the OECD 431 reconstructed human epidermis assay, tissue viability following exposure to the 20% *P. abies* resin extract was 110.3% after 3 min and 97.7% after 1 h relative to the corresponding negative controls. Both values exceeded the viability thresholds of 50% and 15%, confirming classification of the extract as non-corrosive (Supplementary Figure S6, Table 5).

In the full-thickness reconstructed human skin model, tissue viability after 24 h of exposure to the 20% *P. abies* resin extract preparation was 123% in non-stimulated and 105% in cytokine-stimulated relative to the controls. Corresponding values were 127% and 102% for the vehicle and 100% and 120% for hydrocortisone. These findings indicate that the resin extract was compatible with reconstructed human skin under both non-stimulated and inflammatory conditions (Supplementary Figure S7, Table 5).

### 3.9 Human dermatological patch-test tolerability of *Picea abies* resin extract cream

All 200 participants with sensitive skin (173 women and 27 men; mean age, 39.9 years) showed negative patch-test results (Table 5; observed reaction rate: 0%, one-sided 95% upper confidence bound: 1.49%). Dermatological readings were performed 15–20 min after patch removal and at 72 h, with no erythema, irritation or other positive cutaneous reactions reported. The *P. abies* resin extract cream was therefore well tolerated under the conditions of the single-application 48-h patch test.

### 3.10 Antimicrobial activity of *Picea abies* resin extract

The 20% *P. abies* resin extract preparation exhibited time-dependent antimicrobial activity against *S. aureus* ATCC 6538 (Supplementary Figure S8, Table 5). Limited activity was observed during the first 4 h of exposure, whereas viable bacterial counts were reduced by 1.85 log₁₀ after 8 h and by >4.98 log₁₀ after 24 h relative to the corresponding saline controls. After 24 h, viable bacterial counts were below the reported enumeration limit (<0.70 log₁₀ CFU/mL).

## 4 DISCUSSION

This multicenter, randomized, double-blind, three-arm study demonstrated favorable barrier, hydration and soothing outcomes following 21 days of twice-daily application of the *P. abies* resin extract cream in adults with atopy-prone, sensitive skin. Improvements in TEWL and stratum corneum hydration were significantly greater than those obtained with the benchmark Aqualan L emollient across all four instrumental outcomes. Aqualan L has previously been clinically evaluated in patients with atopic dermatitis. Its use as part of a combined therapeutic regimen has been associated with improvements in skin dryness, itching, erythema and SCORAD in children with mild-to-moderate atopic dermatitis (Dyudyun et al., 2010). It has also been investigated in a randomized, masked clinical study assessing TEWL and stratum corneum hydration following 21 days of twice-daily application (ClinicalTrials.gov, NCT00846235).

The absence of statistically significant differences between the *P. abies* resin extract cream and its corresponding vehicle in TEWL and hydration suggests that the principal barrier and moisturizing benefits were largely attributable to the shared formulation. These outcomes may be explained by the composition of the moisturizing base, which combined humectants, including glycerin, propanediol, betaine and xylitol, with emollient lipids, including isopropyl myristate, sunflower seed oil and shea butter. Previous clinical research has demonstrated that combined topical application of glycerol and xylitol increases skin hydration and epidermal filaggrin content while reducing TEWL (Korponyai et al., 2017). Furthermore, direct comparisons of emollient formulations have demonstrated substantial differences in their effects on skin hydration, natural moisturizing factor levels and barrier function (Danby et al., 2022). The generally greater improvements observed with both investigational formulations compared with Aqualan L may therefore reflect differences in their overall humectant–lipid systems rather than the contribution of any individual ingredient.

The clinical assessments revealed favorable itching and erythema outcomes following treatment with the *P. abies* resin extract cream. Itching improved in all participants (100%) receiving the extract cream, while erythema improved in 95% of participants at both anatomical sites. The higher proportions of participants showing improvement and lower day-21 clinical severity scores compared with both control formulations suggest potential additional soothing benefits of the resin extract. Participant-reported efficacy and acceptability were consistent with the favorable instrumental and clinical outcomes. High levels of satisfaction and perceived improvements in skin hydration, nourishment and comfort indicate potential suitability of the formulation for daily use.

Of particular interest was the selective reduction in tape-strip TSLP concentrations following treatment with the *P. abies* resin extract cream (12.1% versus 2.7% with the vehicle; *p* = 0.001). TSLP is a keratinocyte-derived epithelial cytokine involved in cutaneous inflammation and can directly activate sensory neurons involved in itch signaling (Wilson et al., 2013). The concurrent improvement in itching and reduction in stratum corneum TSLP concentrations is therefore biologically coherent and suggests a potential contribution of the resin extract to the modulation of itch-associated inflammatory processes. Exploratory molecular docking identified secoisolariciresinol as a promising candidate for further investigation of potential interactions between resin-derived lignans and TSLP. However, experimental validation is required to establish direct molecular binding and its functional significance. The observed biological effects may result from the combined activity of multiple lignans and phenolic acids present in the extract.

In contrast, no statistically significant between-group differences were observed for TARC/CCL17 or TNF-α. Previous *in vitro* studies have nevertheless demonstrated anti-inflammatory and skin-repair-related properties of *P. abies* resin and its constituents. *P. abies* resin extract reduced TNF-α secretion in lipopolysaccharide-stimulated macrophage-like cells (Yamileva et al., 2025), while spruce resin and its major lignan constituent pinoresinol suppressed TNF-α secretion in stimulated peripheral blood mononuclear cells and enhanced primary human keratinocyte proliferation (Haapakorva et al., 2023). More recently, a 30% *P. abies* resin extract cream was shown to reduce IL-1α, IL-6 and IL-8 secretion in stimulated human keratinocytes and increase cellular protein synthesis in human dermal fibroblasts (Parrotta et al., 2026). The absence of a significant TNF-α response in the present clinical study may reflect differences between experimentally stimulated cellular models and the more complex *in vivo* skin environment, as well as the superficial stratum corneum compartment sampled by tape stripping.

The observed time-dependent antimicrobial activity of the resin extract preparation against *S. aureus* is relevant because bacterial colonization is more frequent on atopic dermatitis skin and has been associated with greater lesion severity (Gong et al., 2006). These findings complement previously reported antimicrobial properties of Norway spruce resin preparations (Haapakorva et al., 2018; Parrotta et al., 2026; Sipponen and Laitinen, 2011; Yamileva et al., 2026, 2025). As the assay evaluated the extract preparation rather than the finished cream, further studies are needed to determine the antimicrobial performance of the complete formulation and its effects on skin colonization.

The absence of reported adverse events during the clinical trial and negative reactions among all 200 participants in the separate dermatological patch test support favorable short-term cutaneous tolerability. The laboratory assessments further demonstrated slight-to-mild cellular reactivity below the ISO 10993-5 cytotoxicity threshold, non-corrosivity according to OECD Test Guideline 431 and preserved relative MTT viability in reconstructed full-thickness skin under non-stimulated and cytokine-stimulated conditions. Collectively, these findings support tissue compatibility under the tested experimental conditions and complement previous investigations of the cutaneous tolerability of Norway spruce resin preparations (Parrotta et al., 2026; Yamileva and Multia, 2025).

## 5 CONCLUSIONS

The lignan-rich *P. abies* resin extract cream demonstrated greater improvements in skin barrier function and hydration than the benchmark emollient and was well tolerated during repeated application. The vehicle-controlled comparison suggests that the instrumental benefits were largely attributable to the moisturizing base, whereas the incorporation of the resin extract was associated with lower day-21 itching and erythema scores and a greater reduction in stratum corneum TSLP concentrations. These findings support further investigation of lignan-rich *P. abies* resin extract as a functional ingredient in topical formulations for atopy-prone, sensitive skin, particularly to establish long-term efficacy and elucidate the underlying biological mechanisms.

## DECLARATIONS

### Ethical approval

The study protocol (IT0000844/25 rev.02) was approved by the International Ethics and Integrity Committee, Lainate, Italy (IRB00015082), on 14 November 2025.

### Informed consent

All participants provided written informed consent and privacy authorization before any study-specific procedures were performed.

### Trial registration

ClinicalTrials.gov NCT07573592.

### Data availability

De-identified data may be available from the corresponding author subject to ethics, privacy and sponsor approval. The study is registered at ClinicalTrials.gov (NCT07573592).

### Author contributions

**Kamilla Yamileva:** Writing – review & editing, Writing – original draft, Visualization, Methodology, Investigation. **Simone Parrotta:** Writing – review & editing, Methodology, Investigation, Data curation. **Heidi Reijonen:** Writing – review & editing, Investigation, **Maryam Ghanbarirad:** Writing – review & editing, Methodology, Investigation, Project administration. **Evgen Multia:** Writing – review & editing, Writing – original draft, Visualization, Supervision, Resources, Project administration, Methodology, Investigation, Funding acquisition, Formal analysis, Data curation, Conceptualization.

## Acknowledgements

The authors thank the participants and the clinical and laboratory personnel at Complife Italia S.r.l. and JCI Laboratories for in vitro biological and biocompatibility studies, and dr Nowaczyk Centrum Badań i Innowacji for their support in the dermatological patch-test study. QACS lab are thanked for help with time-kill assays. This work made use of Aalto University Bioeconomy Facilities.

